# Correlating Synovial Fluid PGE_2_, NGF, and CGRP Concentrations With Patient-Reported Outcomes After Total Knee Arthroplasty

**DOI:** 10.64898/2026.12.14.26370450

**Authors:** Mattan R. Orbach, Gabriella Fioravanti, Jino Park, P. Maxwell Courtney, Arthur R. Bartolozzi, Leonardo M. Cavinatto, Ryan E. Tomlinson

## Abstract

Preoperative pain sensitization has been implicated in persistent pain after total knee arthroplasty (TKA), but whether intraoperative synovial levels of key peripheral sensitization mediators are associated with pain and function during the first postoperative year remained unknown. This prospective cohort study enrolled 40 subjects aged 40–75 years undergoing primary unilateral TKA for knee osteoarthritis (Kellgren–Lawrence grade ≥2). Intraoperative synovial concentrations of nerve growth factor (NGF), prostaglandin E₂ (PGE₂), and calcitonin gene-related peptide (CGRP) were measured and patient outcomes were assessed preoperatively and at three, six, and 12 months using the Knee Injury and Osteoarthritis Outcome Score, Pain Catastrophizing Scale, and 12-Item Short Form Health Survey. Spearman correlations assessed associations between biomarker concentrations and both outcome scores and their changes from baseline. No association remained statistically significant after Benjamini–Hochberg adjustment for multiple comparisons, supporting that these measurements only at surgery may miss subsequent changes in pain signaling underlying persistent post-TKA pain. The three mediators not significantly correlating with one another suggests that they are non-redundant and the dominant driver of pain may differ amongst patients, supporting a combined-target treatment approach. Unlike NGF and CGRP, higher PGE₂ showed a consistent pattern at 3 months in unadjusted analyses of nine patients, correlating with greater pain catastrophizing, poorer mental health, worse knee pain, greater difficulty with daily activities, and poorer knee-related quality of life (|*ρ*| ≥ 0.67, *p* < 0.05). These findings provide preliminary effect estimates for larger longitudinal studies, especially for PGE₂ and early recovery after TKA.

## INTRODUCTION

Osteoarthritis (OA) is a common joint disorder and a leading cause of disability worldwide, largely due to chronic pain that limits daily function [1, 2]. The knee is the most affected joint, encompassing approximately 25-30% of the population over the age of 60 [3]. For patients with end-stage knee OA, total knee arthroplasty (TKA) is the only clinical option that can permanently reduce pain, improve function, and restore quality of life [4], and over 94% of TKAs are performed for this indication [4, 5]. The number of TKA surgeries performed each year in the United States has dramatically increased over the last 2 decades [6], with approximately 670,000 TKAs now being performed each year [7]. As the population ages, the number of TKA surgeries is also expected to increase [8]. Although most patients achieve substantial pain relief and improved functional status after TKA, a significant proportion report persistent pain and dissatisfaction following surgery [9–14]. Therefore, identifying factors that could be used to prospectively identify and treat patients with persistent pain is a critical research priority.

Although moderate to severe pain immediately following major surgery is expected, a substantial proportion of TKA patients develop persistent pain well beyond the immediate recovery period. Only 43% of TKA patients report being pain-free at one year [13], up to 44% experience persistent pain at 3 to 4 years [9], and 35.6% report “daily life disturbing pain” at one year [15], a time at which functional recovery plateaus. Patient dissatisfaction is similarly common at 15-20% [4, 5, 7], and is largely influenced by clinical outcomes – most importantly, the presence of persistent pain [11].

While several studies have considered potential risk factors and patient characteristics associated with persistent pain and dissatisfaction after TKA, few studies have attempted to identify the specific pain mechanisms involved. Multiple studies suggest that persistent post-TKA pain has a neuropathic and sensitization component [10, 16–19]. Patients with moderate to severe post-TKA pain after one year had increased mechanosensitivity and widespread pressure/cold hyperalgesia [16]. Pre-operative pain sensitization, as measured by pressure algometry, is also associated with chronic postoperative pain [17]. In total, these findings suggest that susceptibility to persistent pain following TKA may be detectable before surgery as heightened nociceptive signaling in the local joint environment.

One avenue for understanding these mechanisms is the synovial environment. Evidence of synovitis on imaging before TKA has been associated with postoperative pain [20, 21], and histological evidence of synovitis has been correlated with pain in patients with early- and end-stage knee OA [22]. In patients with end-stage knee OA receiving TKA, greater synovitis severity was correlated with worse functional impairment [12]. Additionally, magnetic resonance imaging (MRI)-detected structural changes, including bone marrow lesions, subchondral bone cysts, and subchondral bone attrition, were significantly correlated with histologically assessed synovitis in end-stage knee OA patients [23]. However, there was no correlation between structural changes and most of the synovial pain-related ligands assessed, such as cyclooxygenase-2 (COX-2), interleukin-1β (IL-1β), and interleukin-6 (IL-6). This indicates that the pain-related molecular pathways may not be fully captured by traditional inflammatory cytokines alone, and that additional molecular factors may be involved.

Indeed, several studies have begun to identify relationships between perioperative synovial fluid biomarkers and both early [24–26] and longitudinal [27–31] postoperative outcomes after knee arthroplasty. However, they are limited by the variety of biomarkers assessed, restricted postoperative follow-up intervals, and limited focus on nociceptor-specific signaling molecules. Furthermore, few studies have directly evaluated the key mediators of peripheral sensitization, which include nerve growth factor (NGF), prostaglandin E₂ (PGE₂), and calcitonin gene-related peptide (CGRP), and no studies have evaluated their relationships with longitudinal pain outcomes extending beyond the early postoperative period.

In response to joint inflammation and injury, NGF is produced within the synovial joint and serves as a key neurotrophin that enhances nociceptor excitability and promotes expression of pain-related neuropeptides [32–34]. In fact, elevated synovial NGF levels have been associated with pain severity in OA [35–37]. PGE₂ is a downstream product of cyclooxygenase signaling and lowers nociceptor activation thresholds via E-prostanoid (EP) receptors and is also a mediator of inflammatory pain in OA [38–40]. CGRP is released from peripheral sensory nerve terminals and promotes pain in OA through peripheral sensitization and central pain processing [41–44]. While these mediators have been quantified in the cases of OA [45, 46] or acute postoperative pain [24, 26], their relationship to longitudinal postoperative pain outcomes after TKA has not been reported.

In this study, it is hypothesized that the concentration of pain-signaling ligands CGRP, PGE₂, and NGF in synovial fluid at the time of TKA surgery would be positively correlated with worsening persistent pain outcomes during the first postoperative year. To test this hypothesis, the concentrations of these three biomarkers were quantified in synovial fluid collected at surgery and then correlated with patient-reported outcome scores at 3, 6, and 12 months.

Identifying biochemical predictors of persistent pain may help clarify the underlying mechanisms of poor recovery after TKA and inform future therapeutic strategies and molecular targets for therapy to reduce the number of narcotic prescriptions and improve long-term pain and patient satisfaction.

## METHODS

### Study Design

The protocol for this prospective cohort study (Level II prognostic evidence) was approved by the Thomas Jefferson University Institutional Review Board (IRB) under #18D.078. Patients aged between 40 and 75 years with radiographically confirmed knee OA (i.e., a score of ≥2 on the Kellgren-Lawrence scale) undergoing primary unilateral TKA were enrolled after providing written informed consent. Exclusion criteria included: history of rheumatoid arthritis or other rheumatologic disease, previous open surgeries or infection in the affected knee, pre-operative range of motion with knee flexion contracture >15°, history of chemotherapy or radiation therapy within 5 years, follow-up with complications such as infection, periprosthetic fractures or loosening of the components, being judged by the investigator to be unlikely to comply with follow-up procedures, and simultaneous participation in another clinical study. In total, 40 subjects (19 males / 21 females; mean age: 64.3 ± 7.7 years) were enrolled in the study.

### Data Acquisition

Synovial fluid from affected knees was obtained from each enrolled subject during routine TKA surgery, stored at 4 °C for up to 8 hours, then aliquoted and stored at −80 °C until analysis. Synovial fluid was analyzed separately by enzyme-linked immunosorbent assays (ELISAs) using kits specific for nerve growth factor (NGF) (Invitrogen #EHNGF), prostaglandin E2 (PGE_2_) (R&D Systems #KGE004B), and calcitonin gene-related peptide (CGRP) (Phoenix Pharmaceuticals #EK-015-02). Each assay was performed according to the manufacturer’s specifications in triplicate with appropriate standards and controls, then quantified at the specified wavelength using a microplate reader (Tecan M1000).

### Patient-Reported Outcomes

Subjects enrolled in the study were asked by telephone to complete questionnaires immediately before and three, six, and 12 months after surgery. The following outcomes were calculated: the Pain Catastrophizing Scale (PCS) for pain-related psychological responses, the Knee Injury and Osteoarthritis Outcome Score (KOOS) for knee-specific pain and function, and the 12-Item Short Form Health Survey, Version 2 (SF-12v2) Physical Component Summary (PCS-12) and Mental Component Summary (MCS-12) for overall physical and mental health. Together, these outcomes were used to investigate whether synovial PGE_2_, NGF, and CGRP concentrations were associated with different aspects of recovery after TKA.

In brief, the 13 items on the PCS questionnaire assess catastrophizing thoughts and emotions related to pain, and each item is rated on a 5-point Likert scale ranging from 0 ("not at all") to 4 ("all the time"). Items were summed to yield PCS Total scores with a possible range of 0 to 52, with higher scores indicating greater pain catastrophizing [47]. The 42-item KOOS Knee Survey has five subscales: Symptoms, Pain, Activities of Daily Living (ADL), Sport and Recreation Function (Sport/Rec), and Quality of Life (QOL). Each item is scored on a 5-point Likert scale from 0 (no problems) to 4 (extreme problems) and transformed to an interval score from 0 (extreme problems) to 100 (no knee problems) [48, 49]. The KOOS for Joint Replacement (KOOS, JR) is a 7-item short form taken from the full KOOS and serves as a composite score for knee health. The 7 scores are summed and converted with a Rasch-based conversion table to an interval score from 0 (total knee disability) to 100 (perfect knee health) [50]. The SF-12v2 is a 12-item health survey that assesses: physical functioning, role-physical, bodily pain, general health, vitality, social functioning, role-emotional, and mental health. Responses were scored using PRO CoRE Version 1.1 software (IQVIA QualityMetric Inc., 2017) to generate the Physical Component Summary (SF-12 PCS) and Mental Component Summary (SF-12 MCS) scores. These scores are expressed as norm-based T-scores standardized to a general U.S. population with a mean of 50 and a standard deviation of 10. Higher scores indicate better physical or mental health [51].

### Statistical Analysis

Shapiro-Wilk tests and visual inspection of distribution plots indicated non-normal distributions for both NGF and CGRP concentrations. Accordingly, synovial fluid biomarker concentrations are reported as medians with interquartile ranges (IQRs) for consistency. Associations among synovial fluid NGF, PGE_2_, and CGRP concentrations and between these biomarkers and patient-reported outcomes (PROs) across the three timepoints were assessed using Spearman’s rank correlation coefficient (*ρ*), given the exploratory nature of the study and to account for nonnormal biomarker distributions and influential observations. Focused analyses included PCS Total, KOOS, JR, SF-12 PCS, and SF-12 MCS, while the five KOOS subscales were examined as exploratory outcomes. To also evaluate relationships with the magnitudes of postoperative improvements and account for baseline severity, the same analysis was performed again using the differences in PRO measures from their respective baseline values.

To account for multiple comparisons, five testing families were defined: (1) biomarkers versus focused PROs, (2) biomarkers versus exploratory KOOS subscales, (3) biomarkers versus changes in focused PROs, (4) biomarkers versus changes in exploratory KOOS subscales, and (5) correlations among biomarkers. Within each family of tests, *p* values were adjusted (*p*_adj_) using the Benjamini–Hochberg false discovery rate procedure. All statistical tests were two-sided, with adjusted *p* < 0.05 considered statistically significant within each family. Subjects with available data for both variables were included in each pairwise analysis, and as such, sample sizes varied across comparisons. Analyses with fewer than five paired observations were excluded, because statistical significance (two-sided *α* = 0.05) cannot be reached at *n* ≤ 4. Correlation coefficients (*ρ*), unadjusted and adjusted *p* values, and sample sizes (*n*) were reported for each comparison. Statistical analyses were performed using SPSS v29.0.2.0 (IBM Corp.), and plots were generated using Prism 10 (GraphPad Software).

## RESULTS

### Baseline concentrations of NGF, PGE_2_, and CGRP

The median synovial fluid concentrations at the time of surgery were 6.3 pg/mL for NGF (IQR: 6.2 – 6.7, *n* = 36), 1092.2 pg/mL for PGE_2_ (IQR: 803.8 – 1500.1, *n* = 38), and 1107.7 pg/mL for CGRP (IQR: 901.6 – 1377.8, *n* = 36). None of the biomarkers were significantly correlated with one another (Figure 1); the interrelationships were PGE_2_ and CGRP (*ρ* = 0.16, *p* = 0.344, *p*_adj_ = 0.344, *n* = 36), PGE_2_ and NGF (*ρ* = 0.26, *p* = 0.127, *p*_adj_ = 0.218, *n* = 36), and CGRP and NGF (*ρ* = 0.25, *p* = 0.146, *p*_adj_ = 0.218, *n* = 36).

**Figure 1.**
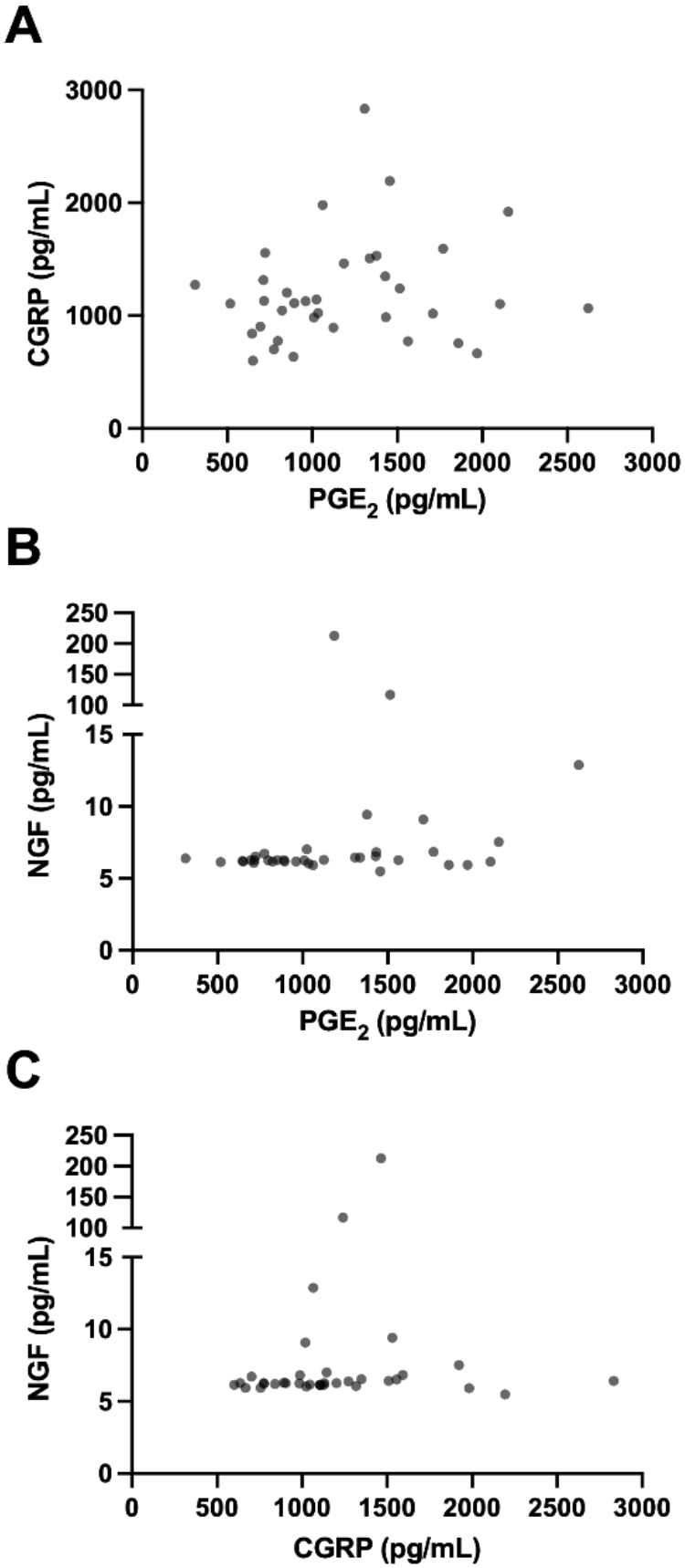
Correlations amongst intraoperative synovial fluid biomarker concentrations. No statistically significant associations were found between (A) prostaglandin E₂ (PGE₂) and calcitonin gene-related peptide (CGRP) (*ρ* = 0.16, *p*_adj_ = 0.344), (B) PGE₂ and nerve growth factor (NGF) (*ρ* = 0.26, *p*_adj_ = 0.218), and (C) CGRP and NGF (*ρ* = 0.25, *p*_adj_ = 0.218), where *n* = 36 per panel. Correlations were assessed using Spearman’s *ρ*, and *p_adj_* are *p* values that are two-sided and adjusted across the three comparisons using the Benjamini–Hochberg procedure.

### Synovial biomarker associations with selected patient-reported outcomes

No correlations between synovial biomarker concentrations and PCS Total, KOOS, JR, SF-12 PCS, or SF-12 MCS scores were statistically significant (*p*_adj_ ≥ 0.420) after adjustment for multiple comparisons (Table 1). Four correlations had unadjusted *p* values that were significant. Preoperatively, CGRP was negatively correlated with PCS Total (*ρ* = −0.46; *p* = 0.024; *p*_adj_ = 0.420; *n* = 24), and PGE₂ was positively correlated with SF-12 PCS (*ρ* = 0.41; *p* = 0.041; *p*_adj_ = 0.420; *n* = 25). Postoperatively, PGE₂ was positively correlated with PCS Total at 3 months (*ρ* = 0.71; *p* = 0.031; *p*_adj_ = 0.420; *n* = 9), and NGF was negatively correlated with PCS Total at 6 months (*ρ* = −0.76; *p* = 0.046; *p*_adj_ = 0.420; *n* = 7). However, none of these associations remained statistically significant after adjustment. Correlations with SF-12 component scores at 12 months were excluded because fewer than five paired observations were available. No significant correlations were identified between biomarker concentrations and changes from baseline in the focused PROs, regardless of adjustment for multiple comparisons (*p* ≥ 0.068; *p*_adj_ ≥ 0.374; Table 2).

**Table 1.** Focused analyses of associations between synovial biomarker concentrations and patient-reported outcome scores. Concentrations of nerve growth factor (NGF), prostaglandin E₂ (PGE₂), and calcitonin gene-related peptide (CGRP) in synovial fluid collected at surgery were correlated with patient-reported outcome scores obtained preoperatively and at 3, 6, and 12 months postoperatively. Outcomes included the Pain Catastrophizing Scale total score (PCS Total), the Knee Injury and Osteoarthritis Outcome Score for Joint Replacement (KOOS, JR), and the Physical Component Summary (SF-12 PCS) and Mental Component Summary (SF-12 MCS) scores of the 12-Item Short Form Health Survey. Values are presented as *ρ* (*p*; *p_adj_*; *n*), where *ρ* is Spearman’s rank correlation coefficient, *p* is the two-sided unadjusted p value, *p_adj_* is the Benjamini–Hochberg adjusted *p* value for these 42 eligible comparisons, and *n* is the number of paired observations. Higher PCS Total scores indicate greater pain catastrophizing. Higher KOOS, JR scores indicate better knee health, and higher SF-12 PCS and SF-12 MCS scores indicate better physical and mental health, respectively. — Not calculated; fewer than five paired observations.

| **Outcome** | **Timepoint** | **NGF, *ρ* (*p*; *p*<sub>adj</sub>; *n*)** | **PGE<sub>2</sub>, *ρ* (*p*; *p*<sub>adj</sub>; *n*)** | **CGRP, *ρ* (*p*; *p*<sub>adj</sub>; *n*)** |
|---|---|---|---|---|
| PCS Total | Preoperative | -0.07 (0.728; 0.886; 24) | -0.03 (0.886; 0.886; 24) | -0.46 (0.024; 0.420; 24) |
|  | 3 months | -0.27 (0.480; 0.695; 9) | 0.71 (0.031; 0.420; 9) | -0.08 (0.828; 0.886; 9) |
|  | 6 months | -0.76 (0.046; 0.420; 7) | 0.36 (0.423; 0.672; 7) | 0.60 (0.154; 0.462; 7) |
|  | 12 months | -0.33 (0.352; 0.623; 10) | 0.41 (0.243; 0.510; 10) | -0.42 (0.227; 0.502; 10) |
| KOOS, JR | Preoperative | 0.38 (0.074; 0.444; 23) | -0.04 (0.839; 0.886; 24) | 0.27 (0.217; 0.502; 23) |
|  | 3 months | 0.18 (0.699; 0.886; 7) | -0.56 (0.192; 0.502; 7) | -0.72 (0.068; 0.444; 7) |
|  | 6 months | 0.80 (0.104; 0.451; 5) | -0.10 (0.873; 0.886; 5) | -0.10 (0.873; 0.886; 5) |
|  | 12 months | 0.78 (0.118; 0.451; 5) | 0.45 (0.450; 0.675; 5) | 0.67 (0.215; 0.502; 5) |
| SF12 PCS | Preoperative | 0.34 (0.108; 0.451; 24) | 0.41 (0.041; 0.420; 25) | 0.21 (0.318; 0.607; 24) |
|  | 3 months | -0.40 (0.286; 0.572; 9) | -0.50 (0.170; 0.476; 9) | -0.52 (0.154; 0.462; 9) |
|  | 6 months | 0.36 (0.432; 0.672; 7) | -0.29 (0.535; 0.725; 7) | -0.68 (0.094; 0.451; 7) |
|  | 12 months | — | — | — |
| SF12 MCS | Preoperative | 0.14 (0.506; 0.708; 24) | -0.18 (0.389; 0.654; 25) | 0.32 (0.129; 0.452; 24) |
|  | 3 months | 0.35 (0.356; 0.623; 9) | -0.67 (0.0499; 0.420; 9) | 0.07 (0.865; 0.886; 9) |
|  | 6 months | -0.07 (0.879; 0.886; 7) | 0.14 (0.760; 0.886; 7) | 0.07 (0.879; 0.886; 7) |
|  | 12 months | — | — | — |

**Table 2:**
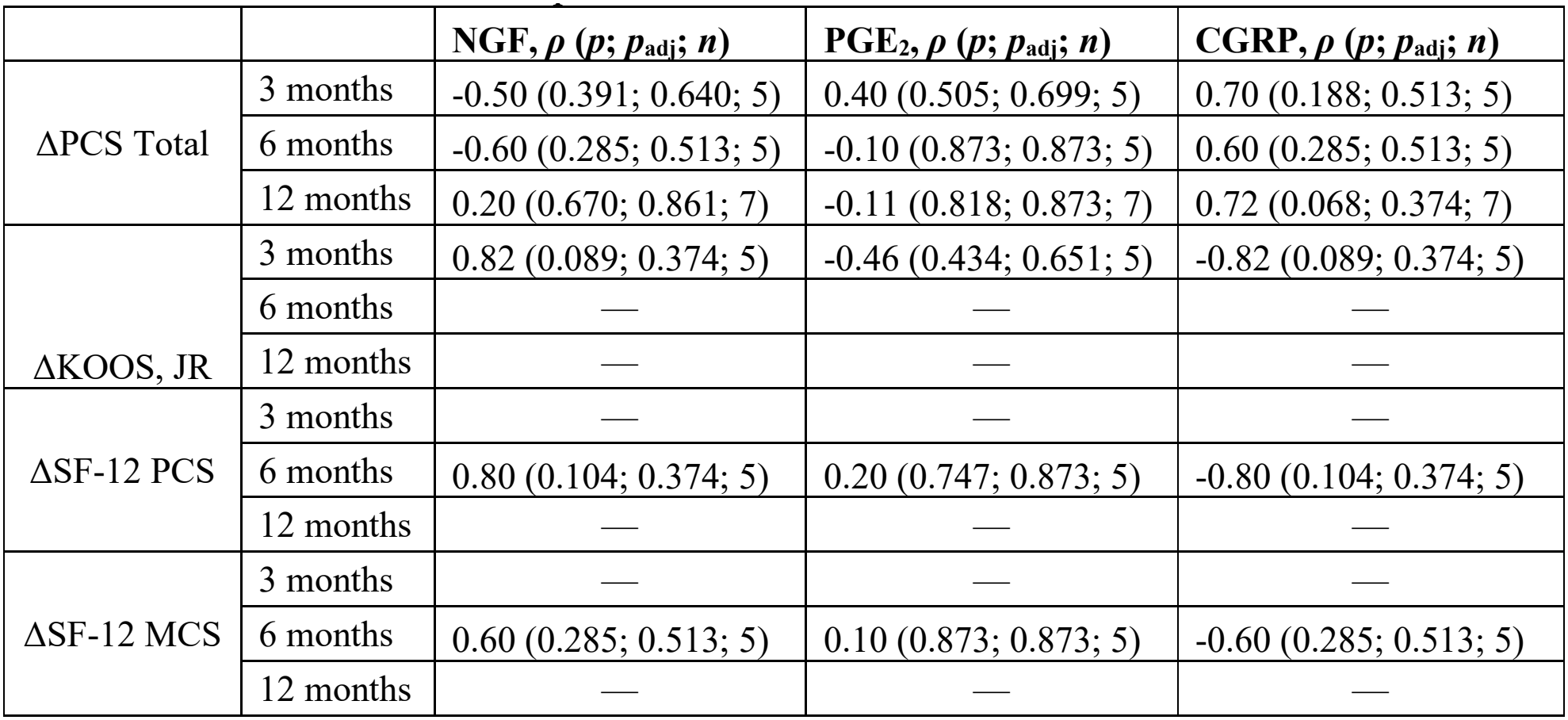
Focused analyses of associations between synovial biomarker concentrations and changes in patient-reported outcome scores. Concentrations of nerve growth factor (NGF), prostaglandin E₂ (PGE₂), and calcitonin gene-related peptide (CGRP) in synovial fluid collected at surgery were correlated with changes from baseline in patient-reported outcome scores at 3, 6, and 12 months postoperatively. Outcomes included the Pain Catastrophizing Scale total score (PCS Total), the Knee Injury and Osteoarthritis Outcome Score for Joint Replacement (KOOS, JR), and the Physical Component Summary (SF-12 PCS) and Mental Component Summary (SF-12 MCS) scores of the 12-Item Short Form Health Survey. Change scores (Δ) were calculated by subtracting the preoperative score from each postoperative score. Values are presented as *ρ* (*p*; *p_adj_*; *n*), where *ρ* is Spearman’s rank correlation coefficient, *p* is the two-sided unadjusted p value, *p_adj_* is the Benjamini–Hochberg adjusted *p* value for these 18 eligible comparisons, and *n* is the number of paired observations. Negative changes in PCS Total indicate reduced pain catastrophizing. Positive changes in KOOS, JR indicate improved knee health, and positive changes in SF-12 PCS and SF-12 MCS indicate improved physical and mental health, respectively.— Not calculated; fewer than five paired observations.

|  |  | **NGF, *ρ* (*p*; *p*<sub>adj</sub>; *n*)** | **PGE<sub>2</sub>, *ρ* (*p*; *p*<sub>adj</sub>; *n*)** | **CGRP, *ρ* (*p*; *p*<sub>adj</sub>; *n*)** |
|---|---|---|---|---|
| ΔPCS Total | 3 months | -0.50 (0.391; 0.640; 5) | 0.40 (0.505; 0.699; 5) | 0.70 (0.188; 0.513; 5) |
|  | 6 months | -0.60 (0.285; 0.513; 5) | -0.10 (0.873; 0.873; 5) | 0.60 (0.285; 0.513; 5) |
|  | 12 months | 0.20 (0.670; 0.861; 7) | -0.11 (0.818; 0.873; 7) | 0.72 (0.068; 0.374; 7) |
| ΔKOOS, JR | 3 months | 0.82 (0.089; 0.374; 5) | -0.46 (0.434; 0.651; 5) | -0.82 (0.089; 0.374; 5) |
|  | 6 months | — | — | — |
|  | 12 months | — | — | — |
| ΔSF-12 PCS | 3 months | — | — | — |
|  | 6 months | 0.80 (0.104; 0.374; 5) | 0.20 (0.747; 0.873; 5) | -0.80 (0.104; 0.374; 5) |
|  | 12 months | — | — | — |
| ΔSF-12 MCS | 3 months | — | — | — |
|  | 6 months | 0.60 (0.285; 0.513; 5) | 0.10 (0.873; 0.873; 5) | -0.60 (0.285; 0.513; 5) |
|  | 12 months | — | — | — |

### Exploratory synovial biomarker associations with KOOS subscales

No correlations between synovial biomarker concentrations and individual KOOS subscale scores were statistically significant after adjustment for multiple comparisons (*p*_adj_ ≥ 0.162; Table 3). At 3 months, PGE₂ was negatively correlated with KOOS Pain (*ρ* = −0.78; *p* = 0.014), Activities of Daily Living (*ρ* = −0.82; *p* = 0.007), and Quality of Life scores (*ρ* = −0.78; *p* = 0.014). However, each of these associations included nine subjects and had an adjusted *p* value of 0.189. PGE₂ was also negatively correlated with KOOS QOL at 12 months (*ρ* = −0.72; *p* = 0.045; *p*_adj_ = 0.392; *n* = 8). CGRP was positively correlated with KOOS Symptoms at 6 months (*ρ* = 0.92; *p* = 0.003; *p*_adj_ = 0.162; *n* = 7) and negatively correlated with KOOS Sport/Rec at 3 months (*ρ* = −0.90; *p* = 0.037; *p*_adj_ = 0.392; *n* = 5). However, these associations met the unadjusted threshold only. No correlations involving NGF were statistically significant, regardless of adjustment.

**Table 3.** Exploratory analyses of associations between synovial biomarker concentrations and individual KOOS subscale scores. Concentrations of nerve growth factor (NGF), prostaglandin E₂ (PGE₂), and calcitonin gene-related peptide (CGRP) in synovial fluid collected at surgery were correlated with individual subscale scores of the Knee Injury and Osteoarthritis Outcome Score (KOOS) obtained preoperatively and at 3, 6, and 12 months postoperatively. The five subscales were Symptoms, Pain, Activities of Daily Living (ADL), Sport and Recreation Function (Sport/Rec), and Knee-Related Quality of Life (QOL). Values are presented as *ρ* (*p*; *p_adj_*; *n*), where *ρ* is Spearman’s rank correlation coefficient, *p* is the two-sided unadjusted p value, *p_adj_* is the Benjamini–Hochberg adjusted *p* value for these 54 eligible comparisons, and *n* is the number of paired observations. Higher KOOS subscale scores indicate fewer knee-related problems. — Not calculated; fewer than five paired observations.

| **Outcome** | **Timepoint** | **NGF, *ρ* (*p*; *p*<sub>adj</sub>; *n*)** | **PGE<sub>2</sub>, *ρ* (*p*; *p*<sub>adj</sub>; *n*)** | **CGRP, *ρ* (*p*; *p*<sub>adj</sub>; *n*)** |
|---|---|---|---|---|
| KOOS Symptoms | Preoperative | -0.32 (0.122; 0.507; 25) | -0.00 (0.985; 1.000; 26) | 0.23 (0.265; 0.617; 25) |
|  | 3 months | -0.10 (0.798; 0.898; 9) | -0.25 (0.516; 0.796; 9) | 0.27 (0.488; 0.778; 9) |
|  | 6 months | -0.40 (0.379; 0.688; 7) | -0.14 (0.758; 0.878; 7) | 0.92 (0.003; 0.162; 7) |
|  | 12 months | 0.55 (0.156; 0.602; 8) | 0.00 (1.000; 1.000; 8) | 0.32 (0.441; 0.744; 8) |
| KOOS Pain | Preoperative | 0.27 (0.202; 0.617; 24) | 0.05 (0.828; 0.912; 25) | 0.39 (0.058; 0.392; 24) |
|  | 3 months | 0.12 (0.764; 0.878; 9) | -0.78 (0.014; 0.189; 9) | -0.43 (0.252; 0.617; 9) |
|  | 6 months | 0.68 (0.094; 0.455; 7) | -0.21 (0.645; 0.811; 7) | -0.43 (0.337; 0.674; 7) |
|  | 12 months | 0.14 (0.731; 0.878; 8) | -0.42 (0.295; 0.637; 8) | 0.00 (1.000; 1.000; 8) |
| KOOS ADL | Preoperative | 0.25 (0.227; 0.617; 25) | 0.09 (0.646; 0.811; 26) | 0.23 (0.273; 0.617; 25) |
|  | 3 months | -0.20 (0.606; 0.811; 9) | -0.82 (0.007; 0.189; 9) | -0.33 (0.381; 0.688; 9) |
|  | 6 months | 0.45 (0.310; 0.644; 7) | -0.74 (0.058; 0.392; 7) | 0.02 (0.969; 1.000; 7) |
|  | 12 months | 0.25 (0.548; 0.810; 8) | -0.36 (0.382; 0.688; 8) | 0.22 (0.608; 0.811; 8) |
| KOOS Sport/Rec | Preoperative | 0.36 (0.084; 0.455; 24) | 0.10 (0.636; 0.811; 25) | 0.27 (0.208; 0.617; 24) |
|  | 3 months | -0.70 (0.188; 0.617; 5) | 0.20 (0.747; 0.878; 5) | -0.90 (0.037; 0.392; 5) |
|  | 6 months | — | — | — |
|  | 12 months | — | — | — |
| KOOS QOL | Preoperative | 0.15 (0.490; 0.778; 24) | 0.34 (0.101; 0.455; 25) | 0.35 (0.096; 0.455; 24) |
|  | 3 months | -0.23 (0.555; 0.810; 9) | -0.78 (0.014; 0.189; 9) | -0.31 (0.413; 0.719; 9) |
|  | 6 months | 0.52 (0.233; 0.617; 7) | -0.52 (0.233; 0.617; 7) | -0.48 (0.274; 0.617; 7) |
|  | 12 months | -0.22 (0.608; 0.811; 8) | -0.72 (0.045; 0.392; 8) | -0.02 (0.955; 1.000; 8) |

No significant correlations were identified between biomarker concentrations and changes from baseline in individual KOOS subscales, regardless of adjustment (*p* ≥ 0.089; *p*_adj_ ≥ 0.684; Table 4). Each included comparison comprised five paired observations. All analyses of changes in KOOS Sport/Rec were excluded because fewer than five paired observations were available.

**Table 4.** Exploratory analyses of associations between synovial biomarker concentrations and changes in individual KOOS subscale scores. Concentrations of nerve growth factor (NGF), prostaglandin E₂ (PGE₂), and calcitonin gene-related peptide (CGRP) in synovial fluid collected at surgery were correlated with changes from baseline in individual subscale scores of the Knee Injury and Osteoarthritis Outcome Score (KOOS) at 3, 6, and 12 months postoperatively. The five subscales were Symptoms, Pain, Activities of Daily Living (ADL), Sport and Recreation Function (Sport/Rec), and Knee-Related Quality of Life (QOL). Change scores (Δ) were calculated as postoperative minus preoperative scores. Values are presented as *ρ* (*p*; *p_adj_*; *n*), where *ρ* is Spearman’s rank correlation coefficient, *p* is the two-sided unadjusted p value, *p_adj_* is the Benjamini–Hochberg adjusted *p* value for these 36 eligible comparisons, and *n* is the number of paired observations. Positive changes in KOOS subscale scores indicate improvement in the corresponding knee-related domain. — Not calculated; fewer than five paired observations.

|  |  | **NGF, *ρ* (*p*; *p*<sub>adj</sub>; *n*)** | **PGE<sub>2</sub>, *ρ* (*p*; *p*<sub>adj</sub>; *n*)** | **CGRP, *ρ* (*p*; *p*<sub>adj</sub>; *n*)** |
|---|---|---|---|---|
| ΔKOOS Symptoms | 3 months | 0.40 (0.505; 0.757; 5) | -0.50 (0.391; 0.757; 5) | -0.20 (0.747; 0.896; 5) |
|  | 6 months | -0.60 (0.285; 0.684; 5) | -0.60 (0.285; 0.684; 5) | 0.60 (0.285; 0.684; 5) |
|  | 12 months | 0.10 (0.873; 0.924; 5) | 0.70 (0.188; 0.684; 5) | -0.60 (0.285; 0.684; 5) |
| ΔKOOS Pain | 3 months | 0.50 (0.391; 0.757; 5) | -0.40 (0.505; 0.757; 5) | -0.70 (0.188; 0.684; 5) |
|  | 6 months | 0.60 (0.285; 0.684; 5) | 0.10 (0.873; 0.924; 5) | -0.60 (0.285; 0.684; 5) |
|  | 12 months | -0.40 (0.505; 0.757; 5) | -0.80 (0.104; 0.684; 5) | -0.10 (0.873; 0.924; 5) |
| ΔKOOS ADL | 3 months | 0.60 (0.285; 0.684; 5) | 0.00 (1.000; 1.000; 5) | -0.80 (0.104; 0.684; 5) |
|  | 6 months | 0.40 (0.505; 0.757; 5) | 0.00 (1.000; 1.000; 5) | -0.40 (0.505; 0.757; 5) |
|  | 12 months | 0.20 (0.747; 0.896; 5) | -0.60 (0.285; 0.684; 5) | -0.20 (0.747; 0.896; 5) |
| ΔKOOS Sport/Rec | 3 months | — | — | — |
|  | 6 months | — | — | — |
|  | 12 months | — | — | — |
| ΔKOOS QOL | 3 months | 0.67 (0.219; 0.684; 5) | -0.82 (0.089; 0.684; 5) | -0.36 (0.553; 0.796; 5) |
|  | 6 months | 0.20 (0.741; 0.896; 5) | -0.41 (0.493; 0.757; 5) | -0.20 (0.741; 0.896; 5) |
|  | 12 months | -0.40 (0.505; 0.757; 5) | -0.80 (0.104; 0.684; 5) | -0.10 (0.873; 0.924; 5) |

## Discussion

This prospective cohort study extends previous investigations of synovial sensitization mediators and acute postoperative pain by examining NGF, PGE₂, and CGRP concentrations measured at surgery in relation to PROs over the first postoperative year. Assessment of pain catastrophizing, knee-specific pain and function, and general physical and mental health allowed a comprehensive investigation of whether these mediators were associated with recovery.

The range of NGF concentrations was in agreement with those previously reported in similar knee OA cohorts [24, 52], and the same applies for CGRP concentrations [45, 53]. The same is true for PGE_2_, which fell within the wide range of concentrations previously reported in synovial fluid of patients with OA [54]. The orders-of-magnitude-wide PGE_2_ concentrations previously reported [26, 54, 55] may be attributed to differences in sample processing and assay methodologies as well as patient-related factors like anti-inflammatory drug exposure and OA severity.

The three pain-associated biomarkers assessed in this study (CGRP, PGE_2_ and NGF) were not significantly correlated with one another, regardless of adjustment for multiple comparisons. To our knowledge, these interrelationships in human knee OA synovial fluid have not been previously reported. A relationship may have been expected given that PGE_2_ upregulates CGRP expression in synovial fibroblasts and infrapatellar fat pad cells from patients with knee OA [56, 57], and NGF drives CGRP-positive sensory innervation in murine models of OA [37]. However, the directionalities of these interrelationships are not all positive. For example, PGE_2_ negatively regulates NGF in human synovial fibroblasts [58, 59] and does not induce NGF in OA chondrocytes [36], and PGE_2_ and CGRP release were unassociated in a mouse OA joint model [60]. The lack of significant correlations may therefore reflect multiple distinct cellular sources, stage-dependent expression in the progression of OA, and limited power to detect weak associations. Nonetheless, this finding suggests that CGRP, PGE_2_ and NGF are non-redundant in synovial fluid of OA patients, which is consistent with the clinical finding that blocking one pathway does not reliably control OA pain. In a randomized clinical trial in knee OA, CGRP blockade with galcanezumab produced no clinically meaningful improvement, whereas celecoxib reduced Western Ontario and McMaster Universities Osteoarthritis Index (WOMAC) pain subscores [61]. Inhibition of NGF with tanezumab improved pain and function but was associated with rapidly progressive OA [62, 63]. Furthermore, because the relative concentrations of these mediators vary between patients, it may imply that the dominant peripheral driver of pain may differ amongst patients, which supports a combined-target treatment approach.

None of the associations between synovial concentrations of the peripheral sensitization mediators and PROs, or their changes from baseline, remained statistically significant after adjustment for multiple comparisons. This finding did not support the hypothesized relationship between higher intraoperative synovial concentrations of the pain-signaling ligands and worse postoperative outcomes. Previous studies provide evidence linking the synovial inflammatory environment to OA symptoms, but these relationships do not extend to associations with longitudinal recovery time points after joint replacement. Previous work reported associations between several synovial inflammatory mediators and preoperative knee pain and function, including an association between higher β-NGF concentrations and poorer function [25]. Their findings relate to symptoms in the arthritic joint, whereas the present study also examined outcomes after surgical treatment.

Similarly, another study reported that preoperative synovial fluid PGE₂ concentrations were associated with preoperative walking pain and pain-related disability, but no significant associations were found between preoperative synovial inflammatory markers and acute postoperative pain after correction for multiple comparisons. In contrast, the same study found that postoperative PGE₂ concentrations in the serum significantly correlated with same-day pain during the first three postoperative days (*ρ* = 0.35–0.42) [26]. These findings suggest that the relationships between PGE₂ and pain may depend on whether PGE₂ is measured in serum or synovial fluid and timing relative to surgery. Although their assessment was limited to acute recovery, the absence of significant associations between preoperative synovial markers and postoperative pain is consistent with the lack of adjusted associations observed in the present study over longer follow-up time points. In another study, it was demonstrated that intra-articular NGF concentrations significantly increased by postoperative day 2 in patients undergoing TKA for OA. On day 2, they reported a weak positive correlation (*r* = 0.35), without reported statistical significance, between visual analog scale pain score and same-day NGF concentrations [24]. Together, these PGE₂ and NGF findings highlight the importance of timing relative to surgery. Even when PGE₂ or NGF were measured on the same day as postoperative pain, the strength of the correlations was not clinically relevant. A single intraoperative synovial measurement of any one of the pain-signaling ligands included in the current study may therefore be even less informative about pain reported months later. In other words, such synovial measurements at surgery may miss subsequent changes in pain signaling, limiting what they can reveal about the processes underlying persistent post-TKA pain.

NGF and CGRP showed inconsistent associations across PROs and timepoints, with nominal associations suggesting both better and worse outcomes at higher concentrations. However, at the three-month postoperative time point, higher intraoperative PGE₂ concentrations consistently showed nominally significant associations with worse outcomes across several PROs before adjustment for multiple comparisons. In the focused analyses, higher concentrations were nominally associated with greater pain catastrophizing and were inversely related to SF-12 mental health status. In the exploratory analyses, higher PGE₂ concentrations were associated with lower KOOS Pain, Activities of Daily Living, and Quality of Life scores before adjustment, indicating worse outcomes in each domain. Together, these findings suggest a possible relationship with both psychological distress and knee-specific pain and functional limitations during early recovery. Although this pattern is consistent with prostaglandin-mediated nociceptive signaling and sensitization [64], these associations included only nine subjects, and none remained statistically significant after adjustment. Therefore, this pattern warrants further investigation with a larger sample size.

Our comprehensive set of PROs provided a broader assessment of recovery but also increased the number of comparisons, which reduced the power to detect individual associations. Furthermore, the incomplete PRO data and loss to follow-up limited sample sizes for comparisons. Thus, the precision of the correlations, particularly for changes in PRO scores from baseline, for which each eligible analysis included only five to seven subjects, was poor. Nonetheless, the results provide preliminary effect estimates for further investigation. Another limitation was that synovial biomarkers were measured only preoperatively. Future work with larger cohorts and serial synovial sampling may evaluate whether perioperative or persistent postoperative synovial changes are more closely related to longitudinal TKA recovery outcomes. Such work may also attempt to establish clinical thresholds for risk stratification and could help distinguish the contribution of the pre-existing pathologic joint environment from the inflammatory response to TKA. Future studies could also further investigate whether preoperative responses to non-steroidal anti-inflammatory drugs, anti-NGF therapies, or anti-CGRP therapies are associated with the risk of persistent pain after TKA.

### Conclusions

Synovial NGF, PGE₂, and CGRP concentrations showed no significant pairwise correlations at TKA. These results suggest that each pain-associated biomarker is non-redundant in the osteoarthritic joint environment, supporting therapies that target multiple pain pathways. No association with patient-reported recovery remained significant after correction for multiple comparisons, indicating that these measurements only at surgery may miss subsequent changes in pain signaling and sensitization underlying persistent post-TKA pain. Despite limited follow-up, this study provides preliminary effect size estimates for larger longitudinal studies, particularly for the consistent and nominally significant associations between higher intraoperative PGE₂ concentrations and worse PROs at three months, which warrant further investigation.

## Data Availability

All data produced in the present study are available upon reasonable request to the authors.

## Acknowledgements

This project was funded in part by the Thomas Jefferson University Provost’s Pilot Clinical Research Award (LMC, RET). Research in the Tomlinson lab is supported by NIH (AR074953, DE028397) and the Rothman Orthopaedic Institute.

## Conflicts of Interest

The authors have no conflicts of interest to declare.

## AUTHOR CONTRIBUTIONS

Conceptualization: LMC, RET; Investigation: MRO, GF, JP, PMC, ARB, LMC; Visualization: MRO; Writing: MRO, LMC, RET; Supervision: LMC, RET; Funding Acquisition: LMC, RET

## Notes

### Competing Interest Statement

The authors have declared no competing interest.

### Author Declarations

The Thomas Jefferson University Institutional Review Board (IRB) approved this study under protocol #18D.078.

